# Predicting Deterioration from Routine Vital Signs in the Emergency Department: Development and External Validation of Deep Learning Models

**DOI:** 10.64898/2026.12.20.26370851

**Authors:** Han-Ching Chui, Ting-Yun Huang, He-Kai Cheng, Joyce Tzu-Yu Liu

**Author notes:** These authors contributed equally to this work (Han-Ching Chui, Ting-Yun Huang).

## Abstract

Clinical deterioration in the emergency department (ED) often develops after triage, yet the vital signs available to detect it are charted sparsely and at irregular intervals. Most prediction models either look at the patient once or resample these measurements onto fixed time grids, which requires imputation and discards when each measurement was taken. We instead represent every charted vital-sign measurement as an event, defined by its type, value, and elapsed times, and model the resulting sequences with long short-term memory (LSTM) networks, without imputation or binning. We train on 393,836 visits from MIMIC-IV-ED to forecast ED-to-ICU transfer, tachycardia, and hypotension 1 to 5 hours ahead, and test transportability without retraining on two external EDs in the United States (MC-MED, 117,223 visits) and Taiwan (6,246 visits). The models reach an AUROC of 0.90 to 0.96 internally and 0.78 to 0.97 externally, and outperform a Modified Early Warning Score (MEWS) baseline for ED-to-ICU transfer at every site and forecasting horizon. Transportability depends on how the outcome is defined: physiologic outcomes defined by fixed thresholds carry over across health systems, whereas ICU transfer, a label set by local care decisions, degrades at both external sites; at MC-MED, fine-tuning on 20% of local stays brings it within about 0.01 AUROC of a site-native model. Feature attribution further shows that the models learn local charting practice: a missing temperature measurement signals risk where vital signs are charted by hand, but not where monitoring is continuous.

## 1 Introduction

Emergency department (ED) care begins under diagnostic uncertainty: about one in five patients presents with a nonspecific complaint, and up to half of acute patients leave without a definite diagnosis [1–4]. Triage assigns acuity once, at arrival, and the intensity of subsequent observation follows from that single assignment [5, 6]. Crowding and boarding now keep many patients in the ED for hours [7, 8], and prolonged boarding is associated with treatment delay and higher mortality [9, 10], yet physiologic surveillance remains a series of manual spot checks [11]. Initial acuity is an imperfect guide to who will worsen: only 66% of patients who needed a life-saving intervention were placed in the two most urgent triage levels [12], and 31% of medical patients with normal vital signs on arrival developed abnormal values within 24 hours [13]. Deterioration is usually visible beforehand: 59% of patients who arrested in hospital had an abnormal vital sign in the preceding 1 to 4 hours [14], and in the ED, changes in blood pressure and respiratory rate over the first 3 hours predicted deterioration independently of the values on arrival [15]. Each hour of delay before intensive care unit (ICU) transfer is associated with higher odds of death [16].

Early warning scores such as the Modified Early Warning Score (MEWS) [17] and the National Early Warning Score (NEWS) [18] summarize physiology at a single time point, ignore trajectories that carry additional information [19], and were developed for inpatient wards; a systematic review rated all such development and validation studies at high risk of bias [20]. Machine learning scores outperform them on wards [21, 22]. In the ED, most prediction models take a single look at the patient, at triage [23, 24] or at admission [25]; models that use serial ED data have relied on continuous monitoring [26], hourly aggregation [27], or multimodal inputs including laboratory results and imaging [28].

Vital signs charted during routine ED care pose a distinct representation problem. They are sparse, recorded at irregular intervals, and charted at different rates for different variables. The common approach discretizes time into fixed bins and imputes empty cells, which manufactures values and discards when measurements were taken [29, 30]. Representations that treat each observation as a token or event avoid both steps [31, 32], and a recent ward study found that preserving missingness improved prediction across hospitals [32]. The pattern of measurement, however, is itself produced by local care processes [33, 34]: what a model learns from whether a variable was charted may help at the development site and fail elsewhere. The same applies to outcomes. A label defined by a care decision, such as ICU admission, embeds local practice, whereas a label defined by a physiologic threshold does not [34]. Which deterioration outcomes and which input signals survive transport between EDs is therefore an empirical question, and answering it requires validation in independent settings [35].

We aimed to develop event-based long short-term memory (LSTM) models that read routinely charted ED vital signs as they are recorded, without imputation or aggregation, to predict ED-to-ICU transfer, tachycardia, and hypotension within the subsequent 1 to 5 hours; to evaluate their transportability to two external EDs in the United States and Taiwan, without retraining and after local adaptation; and to examine how outcome definition and measurement patterns shape that transportability. Tachycardia and hypotension are physiologic events and standard criteria for rapid response activation [36, 37]. We included them because ICU transfer marks the end of deterioration rather than its start: hypotension is the most common documented antecedent of cardiac arrest, death, and unplanned ICU admission [38], and about 1 in 10 ED patients with a heart rate of 130/min or more or a systolic pressure below 90 mm Hg still deteriorates after admission [39]. Our contributions are as follows:

- An event-level representation of routinely charted ED vital signs that needs no imputation, binning, or continuous monitoring.
- A cross-national external validation that separates outcomes by how they are defined.
- Evidence that the measurement patterns such models learn are site-specific.

## 2 Methods

### 2.1 Datasets

We used three retrospective ED datasets from different health systems and countries (Figure 1A): one for model development and two for external validation. MIMIC-IV-ED (Medical Information Mart for Intensive Care IV, Emergency Department module), the development cohort, contains approximately 425,000 visits to the Beth Israel Deaconess Medical Center ED (Boston, Massachusetts) from 2011 to 2019 [40]; ICU admission times were obtained by linkage to MIMIC-IV [41, 42]. MC-MED (Multimodal Clinical Monitoring in the Emergency Department) contains 118,385 adult visits to monitored beds of the Stanford adult ED (California) from September 2020 to September 2022 [43, 44]. Both are deidentified and available through PhysioNet under credentialed data use agreements [45]. The third cohort comprised all ED arrivals at Shuang Ho Hospital, a medical center in New Taipei City, Taiwan, from March to June 2026; the Institutional Review Board of Taipei Medical University approved the study (N202502050) and waived informed consent. Because ED departure times were not reliably recorded at Shuang Ho, the end of each stay was set to 30 minutes after the last recorded vital sign. We excluded visits with a nonstandard disposition (transfer to another facility, left without being seen, eloped, left against medical advice, or death in the ED), a recorded departure time before arrival, or missing age, sex, or triage level. MC-MED and Shuang Ho served as independent external validation cohorts.

**Figure 1:**
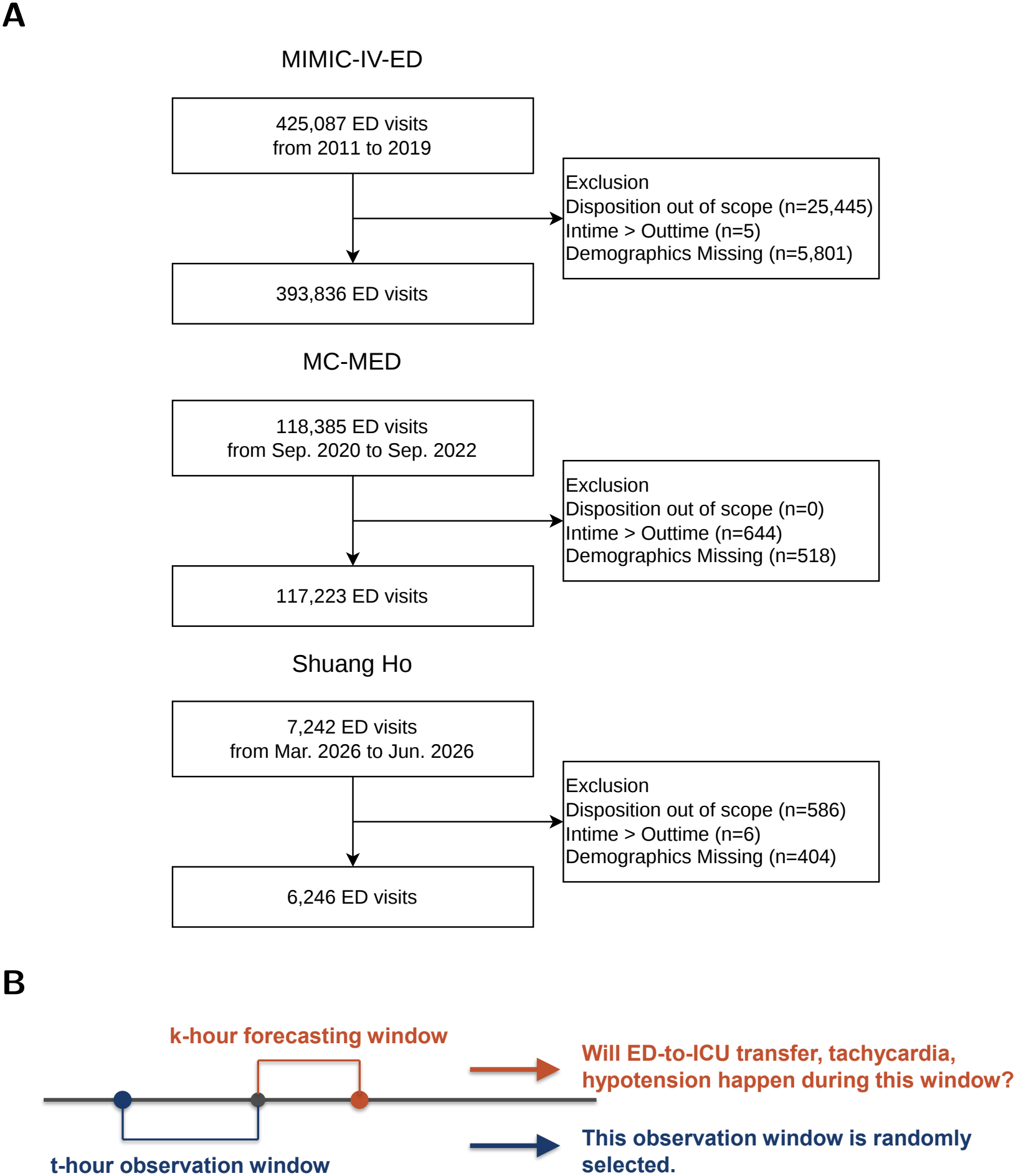
Study design. (A) Cohort selection at each site. Exclusions were a nonstandard ED disposition, a recorded departure time preceding arrival (Intime *>* Outtime), or missing age, sex, or triage level. (B) Sample construction. A 1-hour observation window, placed at random within the stay, is the model input; outcomes are assessed in the following *k*-hour forecasting window (*k* = 1 to 5).

### 2.2 Sample construction

For each ED stay, a 1-hour observation window served as model input and was immediately followed by a *k*-hour forecasting window (*k* = 1 to 5; denoted 1+*k*) in which outcomes were assessed (Figure 1B). A short observation window matches an early-warning use in which an alert is issued from the most recent data (Appendix A). Horizons of 1 to 5 hours span the interval in which action remains possible: sepsis guidance expects review and treatment within 1 hour [46, 47], abnormal vital signs precede in-hospital arrest by 1 to 4 hours [14], and on wards the median interval from the first critical warning score to ICU transfer was 5.4 hours [16]. We sampled up to five nonoverlapping observation windows per stay at random positions. Stays were assigned to training, validation, and test partitions before windows were sampled, so all windows from a stay remained in one partition.

### 2.3 Input representation

Inputs were six vital signs—heart rate, respiratory rate, systolic and diastolic blood pressure, oxygen saturation, and temperature—plus age, sex, and triage level. Triage used the Emergency Severity Index in MIMIC-IV-ED and MC-MED and the Taiwan Triage and Acuity Scale at Shuang Ho; both are 5-level scales with level 1 most urgent, so a common 1-to-5 coding was used [5, 6]. Each vital-sign measurement was encoded as an event with four fields: vital-sign identity, measured value, time since the previous measurement of any vital sign (Δ*t*_global_), and time since the previous measurement of the same vital sign (Δ*t*_local_). Values and demographic variables were standardized with training-set means and standard deviations, and elapsed times were log-transformed. Vital signs recorded at triage were included as the first events of the stay. Events entered the model as recorded, without imputation or aggregation to fixed intervals, so the timing and absence of measurements were available to the model.

### 2.4 Outcomes

We predicted three outcomes within the forecasting window: ED-to-ICU transfer, hypotension (*≥*1 systolic blood pressure *<*90 mm Hg), and tachycardia (*≥*1 heart rate *>*130/min). The physiologic thresholds correspond to the highest-risk bands of the National Early Warning Score 2 (NEWS2) and the National Institute for Health and Care Excellence (NICE) sepsis guidance and to published ED vital-sign trigger criteria [46, 48–50]; we used 130/min rather than the conventional 100/min [51] because mild tachycardia from pain or fever rarely prompts intervention. In MIMIC-IV-ED and MC-MED, ICU transfer was labeled at the time the patient left the ED for the ICU. At Shuang Ho, where transfer timestamps were incomplete, it was labeled at the physician’s ICU-admission decision documented in nursing records.

### 2.5 Model architecture and training

The model reads each vital sign as its own event stream (Figure 2). Each event is embedded, and a single LSTM, with weights shared across vital signs, processes events in time order while keeping a separate hidden state for each vital sign, so an event updates only the state of its own vital sign. A vital sign not measured in the window is represented by a zero vector. The six final states are mean-pooled, concatenated with age, sex, and triage level, and passed through a 2-layer fully connected network. A separate model was trained for each outcome and forecasting window, minimizing class-weighted binary cross-entropy. We used 5-fold cross-validation on MIMIC-IV-ED: in each fold, 20% of stays formed the test set and the remainder was split into training (60%) and validation (20%) sets. Because of the number of models, hyperparameters were tuned with Optuna on the training and validation sets of a subset of settings and then held fixed for all models of the same experiment type (Appendix A). For external validation, the five fold-specific models were averaged into an ensemble and applied without further tuning. Models were implemented in Python 3.12 with PyTorch 2.5.1 (CUDA 12.4) and trained on an Ubuntu workstation with a single NVIDIA GeForce RTX 4090 GPU.

**Figure 2:**
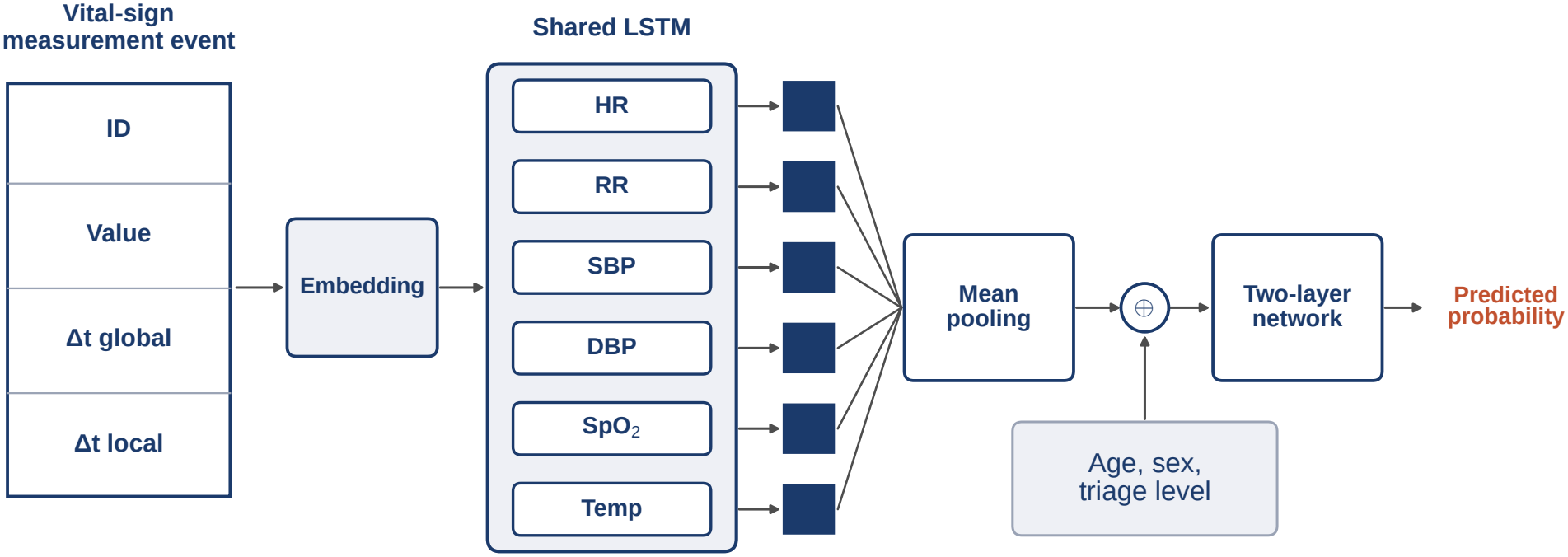
Model architecture. Each vital-sign measurement is an event (identity, value, Δ*t*_global_, Δ*t*_local_). A shared LSTM reads events in time order and keeps a separate hidden state per vital sign; unmeasured vital signs are represented by zero vectors. The six states are mean-pooled, concatenated with age, sex, and triage level, and passed to a 2-layer network.

To isolate the contribution of the representation, we compared it in the 1+3 setting with a conventional alternative in which vital signs were aggregated onto a 15-minute grid and empty cells were filled forward from the last observed value, using the same LSTM backbone and training procedure (Appendix A).

### 2.6 Evaluation

We report the area under the receiver operating characteristic curve (AUROC) and the area under the precision-recall curve (AUPRC). For MIMIC-IV-ED, out-of-fold predictions from the five test folds, which together cover the full cohort, were pooled [52, 53]; at external sites, the ensemble was applied to the full cohort. 95% confidence intervals (CIs) came from 1,000 bootstrap resamples of ED stays, which accounts for correlation among windows from the same stay. As a clinical comparator, we computed the worst MEWS [17] in each observation window, omitting the Alert-Voice-Pain-Unresponsive component, which was not recorded at any site [54]; the high-risk threshold was lowered correspondingly from 5 to 4, and point values for the remaining four components were unchanged. The continuous worst-in-window score was used for receiver operating characteristic (ROC) analysis. We compared AUROC and, at the specificity of MEWS *≥*4, sensitivity, setting the model threshold to the closest specificity at or above that of MEWS; CIs for both differences came from a paired stay-level bootstrap in which the threshold was re-derived in each resample (Appendix A).

### 2.7 Transportability analyses

To separate site effects from model limitations for ED-to-ICU transfer, we compared three conditions at each external site: MIMIC-IV-ED models applied without retraining (zero-shot), the same models after fine-tuning all parameters on a subset equal to 20% of the site’s stays, and models trained natively on site data with the same 5-fold procedure. Zero-shot and fine-tuned models were evaluated on a fixed 70% of stays; the fine-tuning subset was drawn from the remaining 30%. The five fold-specific models were evaluated separately and summarized as mean *±* SD (Appendix A). Because the Shuang Ho label marks a decision rather than a departure, we measured the interval from the documented decision to the last recorded ED vital sign, which underestimates the decision-to-transfer interval.

### 2.8 Feature attribution and measurement patterns

We computed SHAP (SHapley Additive exPlanations) values [55] for the nine inputs in the 1+3 setting, treating all measurements of a vital sign within a window as a single feature, so each window received one value per vital sign. We explained up to 200 windows per site and outcome, balanced by label, using out-of-fold models at MIMIC-IV-ED and the ensemble at external sites (Appendix A). Because attribution pointed to temperature, we compared window-level positive rates between windows with and without a temperature measurement at each site, overall and within triage strata (levels 1–2 and 3–5), to check whether the absence of a temperature merely stood in for acuity.

## 3 Results

### 3.1 Study population

After exclusions, the cohorts comprised 393,836 MIMIC-IV-ED, 117,223 MC-MED, and 6,246 Shuang Ho visits (Figure 1A; Table 1). Shuang Ho patients were older (mean age 63.2 vs 50.6 and 53.2 years). Stay-level prevalence of ED-to-ICU transfer was 4.7% at MIMIC-IV-ED, 2.3% at MC-MED, and 7.8% at Shuang Ho; tachycardia was most prevalent at MC-MED (4.5%) and hypotension at Shuang Ho (7.3%). Prevalence by triage level is shown in Table S1, and characteristics of the sampled observation windows in Table S2. Charting density differed across sites: a median of 6 vital-sign measurements was recorded per 1-hour observation window at MIMIC-IV-ED and Shuang Ho, roughly one set of the six vital signs, compared with 58 at MC-MED, whose monitored beds recorded values more frequently; temperature was the least often recorded vital sign at every site (Table S2).

**Table 1:** Characteristics of the analytic cohorts.

|  | MIMIC-IV-ED<br>(N = 393,836) | MC-MED<br>(N = 117,223) | Shuang Ho<br>(N = 6,246) |
|---|---|---|---|
| Setting | Boston, US | California, US | Taiwan |
| Period | 2011–2019 | 2020–2022 | Mar–Jun 2026 |
| Triage instrument | ESI | ESI | TTAS |
| ICU-transfer label | Departure to ICU | Departure to ICU | Admission decision |
| Age, y, mean (SD) | 50.6 (20.1) | 53.2 (20.4) | 63.2 (19.0) |
| Female | 214,663 (54.5) | 63,634 (54.3) | 3,208 (51.4) |
| Triage level |  |  |  |
| 1 (Resuscitation) | 23,055 (5.9) | 1,059 (0.9) | 506 (8.1) |
| 2 (Emergent) | 130,899 (33.2) | 27,760 (23.7) | 1,378 (22.1) |
| 3 (Urgent) | 212,026 (53.8) | 76,799 (65.5) | 4,314 (69.1) |
| 4–5 (Semi-/nonurgent) | 27,856 (7.1) | 11,605 (9.9) | 48 (0.8) |
| ED length of stay, h, median [IQR] | 5.5 [3.6–8.3] | 5.4 [3.7–7.4] | 5.0 [2.4–19.0]<sup>*a*</sup> |
| Outcome at any time during the stay |  |  |  |
| ED-to-ICU transfer | 18,700 (4.7) | 2,710 (2.3) | 489 (7.8) |
| Tachycardia | 8,591 (2.2) | 5,312 (4.5) | 217 (3.5) |
| Hypotension | 10,636 (2.7) | 6,336 (5.4) | 459 (7.3) |

All rows are summarized per ED stay; characteristics of the sampled observation windows are in Table S2. Values are n (%) unless otherwise indicated. ESI, Emergency Severity Index; IQR, interquartile range; TTAS, Taiwan Triage and Acuity Scale. Outcome prevalence is at the stay level and is independent of the forecasting window. <sup>*a*</sup>Departure time approximated as 30 minutes after the last recorded vital sign.

### 3.2 Discrimination and transportability without retraining

Internally, AUROC exceeded 0.90 for all three outcomes and forecasting windows (Figure 3). For tachycardia and hypotension, AUROC at Shuang Ho was similar to internal values; at MC-MED it was lower by about 0.06 for tachycardia and 0.09 to 0.12 for hypotension. For ED-to-ICU transfer, AUROC was lower at both external sites at every forecasting window. AUPRC for ED-to-ICU transfer increased with longer forecasting windows at all sites; for the physiologic outcomes, AUPRC was highest at the site with the highest prevalence of that outcome.

**Figure 3:**
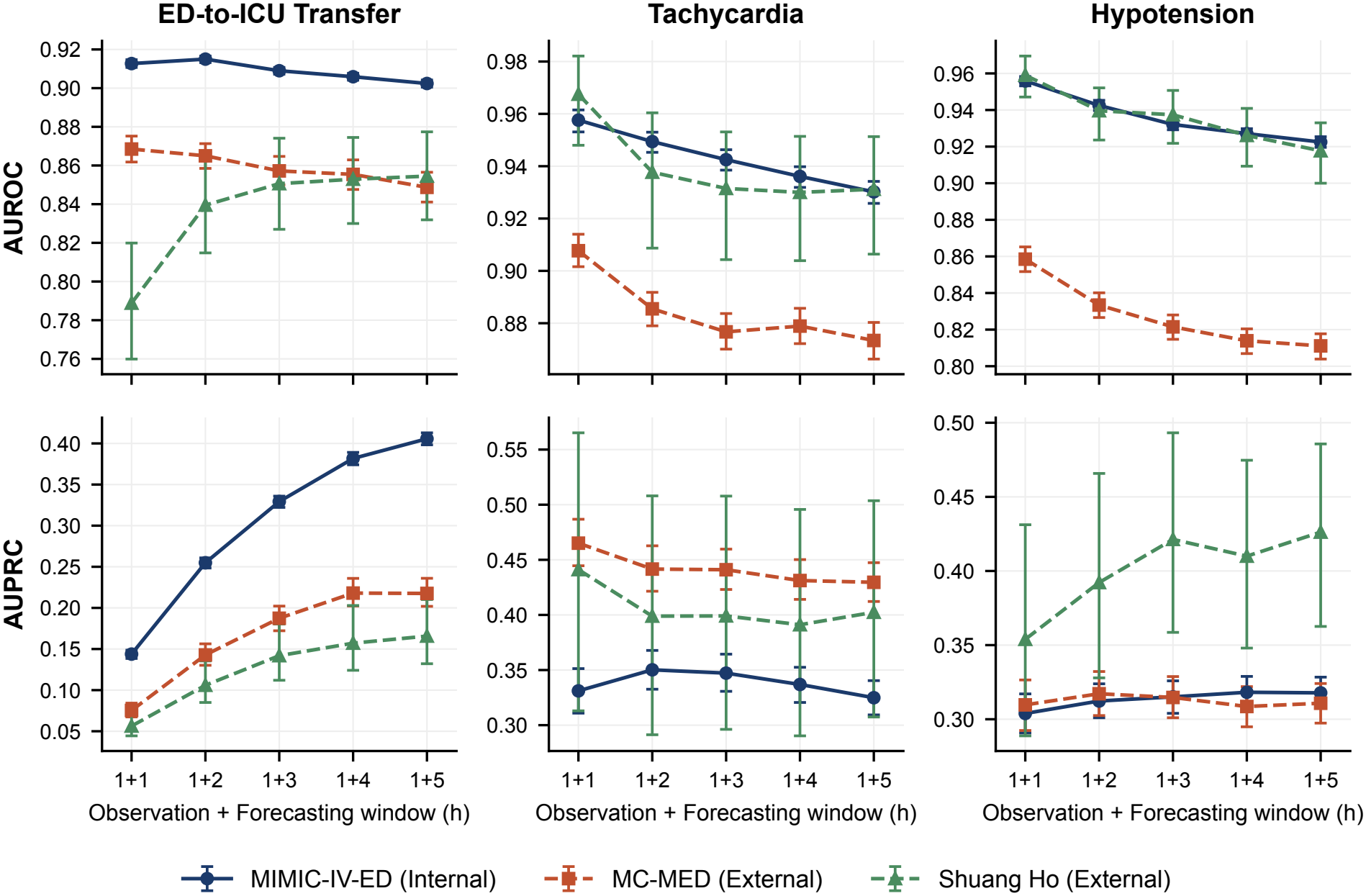
Discrimination by forecasting window without retraining. Results are shown at the development site (MIMIC-IV-ED) and the two external sites. Top, AUROC; bottom, AUPRC. Error bars are 95% CIs from a stay-level bootstrap.

### 3.3 Comparison with MEWS

For ED-to-ICU transfer, the models had a higher AUROC than MEWS at every site and forecasting window (difference 0.096 to 0.246; Table 2; Figure 4; Table S3). At the specificity of MEWS *≥*4, their sensitivity was higher by 19.1 to 27.0 percentage points at MIMIC-IV-ED and MC-MED, and by 12.2 to 13.0 points at Shuang Ho from 1+3 onward. For hypotension, AUROC and sensitivity were higher at every site and window. For tachycardia, AUROC was higher at MIMIC-IV-ED and Shuang Ho, but at MC-MED it was similar (difference *−*0.008 to 0.003) and sensitivity at the MEWS operating point was lower (Tables S4–S5 and Figures S1–S2).

**Figure 4:**
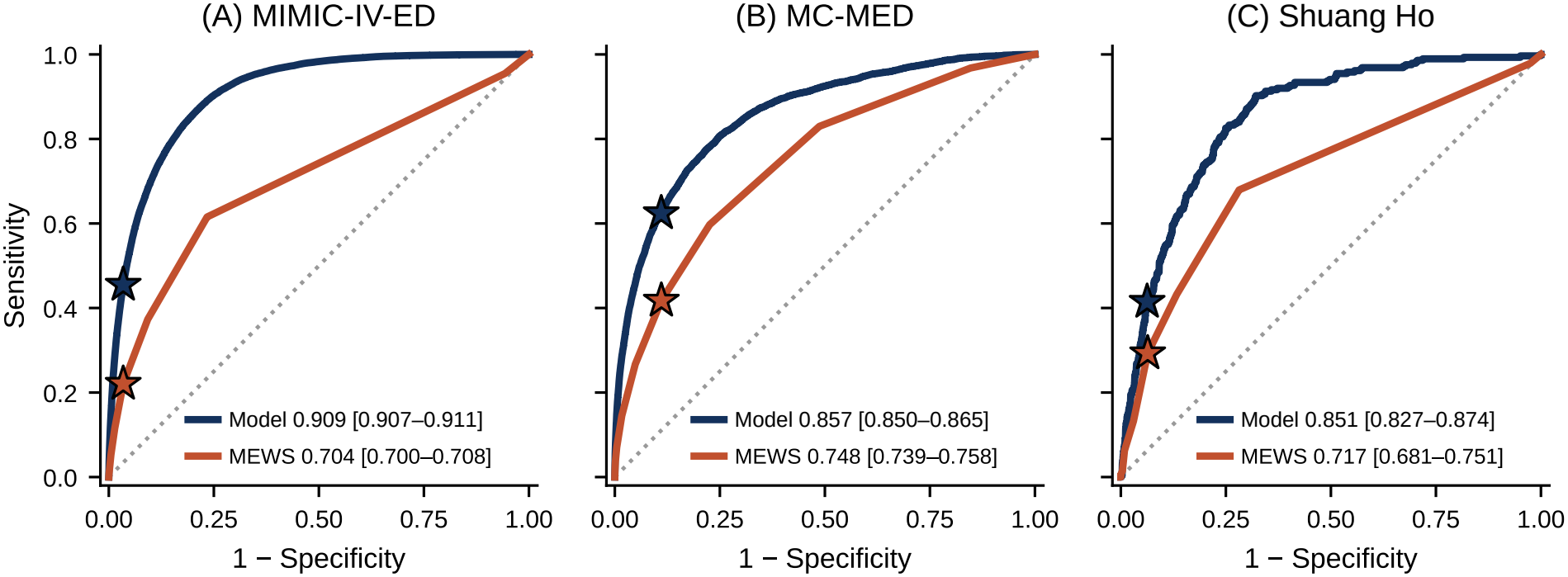
ROC curves of the models and MEWS for ED-to-ICU transfer (1+3). Panels show (A) MIMIC-IV-ED, (B) MC-MED, and (C) Shuang Ho. The MEWS curve connects integer thresholds. Orange star, MEWS *≥*4; navy star, model at the same specificity. Legend values are AUROC (95% CI).

**Table 2:** Event-based models versus MEWS in the 1+3 setting.

|  |  | AUROC |  |  |  | Sensitivity at MEWS specificity |  |  |
| Outcome | Site | Model | MEWS | Δ (95% CI) | Spec., % | MEWS, % | Model, % | Δ (95% CI), pp |
|---|---|---|---|---|---|---|---|---|
| ED-to-ICU | MIMIC-IV-ED | 0.909 | 0.704 | 0.205 (0.201 to 0.209) | 96.6 | 22.1 | 45.5 | 23.4 (22.7 to 24.2) |
|  | MC-MED | 0.857 | 0.748 | 0.109 (0.101 to 0.118) | 88.9 | 41.7 | 62.4 | 20.7 (19.0 to 22.6) |
|  | Shuang Ho | 0.851 | 0.717 | 0.134 (0.103 to 0.167) | 93.6 | 29.3 | 41.5 | 12.2 (4.2 to 19.2) |
| Tachycardia | MIMIC-IV-ED | 0.942 | 0.896 | 0.047 (0.043 to 0.051) | 96.3 | 66.2 | 75.1 | 8.8 (7.8 to 9.9) |
|  | MC-MED | 0.877 | 0.882 | −0.005 (−0.010 to 0.001) | 89.7 | 74.2 | 70.1 | −4.1 (−5.3 to −2.9) |
|  | Shuang Ho | 0.931 | 0.876 | 0.055 (0.027 to 0.094) | 93.9 | 74.6 | 76.1 | 1.5 (−2.8 to 5.8) |
| Hypotension | MIMIC-IV-ED | 0.932 | 0.812 | 0.120 (0.115 to 0.124) | 96.2 | 34.2 | 65.8 | 31.6 (30.4 to 32.9) |
|  | MC-MED | 0.822 | 0.715 | 0.106 (0.100 to 0.113) | 89.2 | 37.0 | 60.2 | 23.3 (21.9 to 24.6) |
|  | Shuang Ho | 0.937 | 0.837 | 0.100 (0.081 to 0.121) | 93.9 | 40.1 | 74.9 | 34.8 (26.8 to 42.1) |

MEWS was computed without its consciousness component; the high-risk threshold was MEWS ≥4. Spec., specificity of MEWS ≥4, at which model sensitivity was read. Δ, model minus MEWS, computed before rounding; pp, percentage points. CIs from a paired stay-level bootstrap (1,000 resamples) with the model threshold re-derived in each resample. Results for all forecasting windows are in Tables S3–S5.

### 3.4 Local adaptation for ED-to-ICU transfer

At MC-MED, zero-shot AUROC was 0.83 to 0.85 across forecasting windows, against 0.90 to 0.93 for native models; after fine-tuning on 20% of stays, AUROC was 0.008 to 0.011 below native performance (Table 3). At Shuang Ho, the gap between zero-shot and native models was largest at 1+1 (0.075) and 0.009 or less from 1+3 onward; fine-tuning recovered 59% of the 1+1 gap. AUPRC followed the same pattern (Table S6). Among the 489 Shuang Ho stays with ICU transfer, the median interval from the documented decision to the last recorded ED vital sign was 84 minutes (IQR 38–148).

**Table 3:**
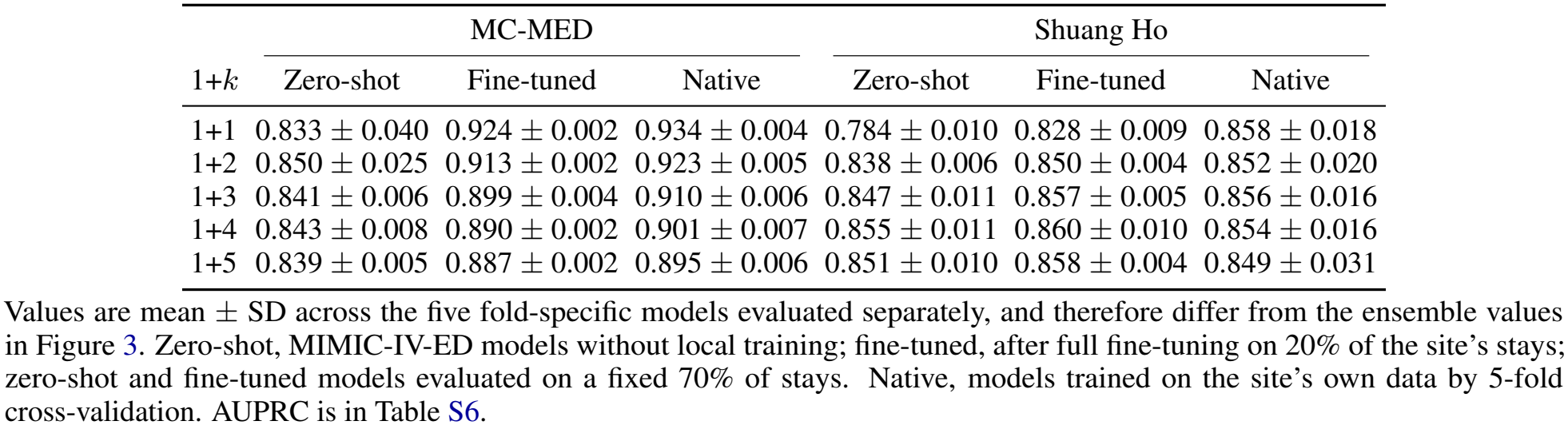
AUROC for ED-to-ICU transfer at external sites: zero-shot, fine-tuned, and native models.

### 3.5 Feature attribution and measurement patterns

Triage level was the most important input for ED-to-ICU transfer at all three sites, with less urgent levels lowering predicted risk (Figure 5); for tachycardia and hypotension, heart rate and systolic blood pressure dominated (Figures S3–S4). At MIMIC-IV-ED, temperature ranked second for all three outcomes. Temperature was recorded in 82.0% of observation windows at MIMIC-IV-ED, 63.0% at Shuang Ho, and 39.6% at MC-MED. Windows without a temperature measurement were 2.6 to 3.6 times as likely to be positive as windows with one at MIMIC-IV-ED and Shuang Ho, but not at MC-MED (ratio 0.7 to 1.0; Table 4). Within high-acuity (levels 1–2) and lower-acuity (levels 3–5) strata, the ratio remained 1.5 to 5.5 at MIMIC-IV-ED and Shuang Ho and was 0.7 to 1.7 at MC-MED (Table S7).

**Figure 5:**
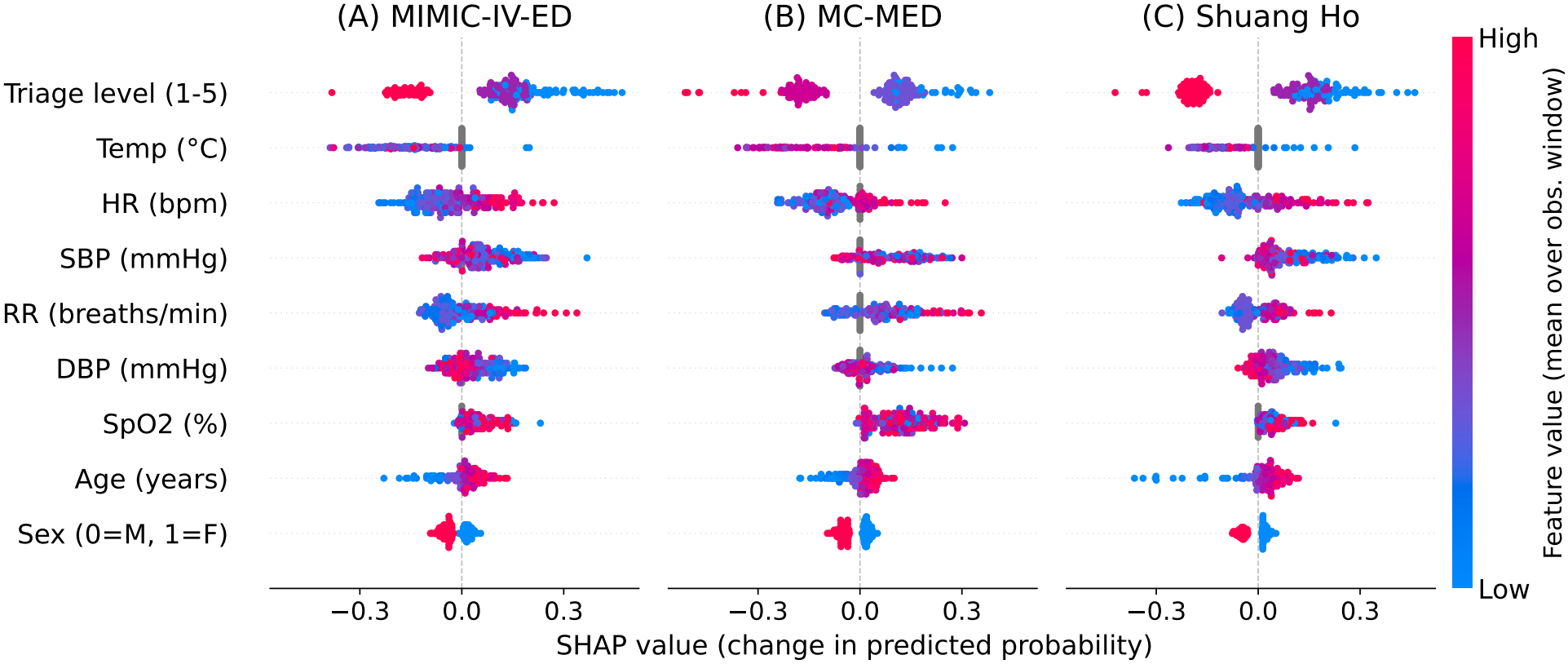
SHAP values for ED-to-ICU transfer (1+3). Panels show (A) MIMIC-IV-ED, (B) MC-MED, and (C) Shuang Ho. Each point is one observation window; position shows the input’s contribution to predicted probability and color its value (window mean), from low (blue) to high (red). Gray points are windows in which that vital sign was not measured. Inputs are ordered by mean absolute SHAP value at MIMIC-IV-ED, and the same order is used in all panels.

**Table 4:** Window-level positive rate by whether temperature was measured in the observation window (1+3).

|  | MIMIC-IV-ED |  |  | MC-MED |  |  | Shuang Ho |  |  |
| Outcome | Meas. | Not | Ratio | Meas. | Not | Ratio | Meas. | Not | Ratio |
|---|---|---|---|---|---|---|---|---|---|
| Windows, n | 842,849 |  |  | 281,494 |  |  | 9,365 |  |  |
| Windows with temperature, % | 82.0 |  |  | 39.6 |  |  | 63.0 |  |  |
| ED-to-ICU transfer | 2.59 | 8.76 | 3.4 | 1.73 | 1.78 | 1.0 | 1.61 | 5.71 | 3.5 |
| Hypotension | 0.94 | 2.41 | 2.6 | 3.56 | 2.79 | 0.8 | 1.42 | 5.16 | 3.6 |
| Tachycardia | 0.48 | 1.30 | 2.7 | 2.45 | 1.81 | 0.7 | 0.75 | 2.45 | 3.3 |

Window-level analysis: each sampled observation window (up to 5 per stay) is counted once, and the positive rate is the percentage of windows in each group followed by the outcome. Meas., temperature measured in the observation window; Not, not measured; Ratio, positive rate when not measured divided by the rate when measured. MC-MED includes only visits to monitored beds. Results stratified by triage level are in Table S7.

### 3.6 Representation ablation

In the 1+3 setting, the event-based representation and the 15-minute grid with forward filling performed similarly (Table S8). At MIMIC-IV-ED, the event-based representation had higher AUROC for all three outcomes (by 0.003 to 0.013) and higher AUPRC (by 0.011 to 0.036). At Shuang Ho, AUROC differed by 0.003 or less. At MC-MED, the grid had higher AUROC for ED-to-ICU transfer (0.863 vs 0.842) and tachycardia (0.891 vs 0.872), and the event-based representation for hypotension (0.817 vs 0.812).

## 4 Discussion

Event-based LSTM models that read routinely charted ED vital signs, without imputation or binning, predicted ED-to-ICU transfer, tachycardia, and hypotension 1 to 5 hours ahead. When transported to EDs in California and Taiwan, the outcomes split into two groups. Threshold-defined physiologic outcomes largely retained discrimination without retraining; the decision-defined outcome, ED-to-ICU transfer, did not, and recovered with a modest amount of local data. Attribution showed that part of what the models learned at the development site was the documentation routine rather than physiology.

### 4.1 Outcome definition determines what transports

A vital-sign threshold means the same thing in every hospital; an ICU admission is a local decision shaped by bed availability, admission criteria, and workflow. The fine-tuning results place the ED-to-ICU transfer gap in the site rather than the method: at MC-MED, 20% of local stays brought zero-shot models to within about 0.01 AUROC of models trained entirely on local data. At Shuang Ho, the gap likely had a different source. Its label marks the physician’s decision, a median of at least 84 minutes before departure, whereas the MIMIC-IV-ED label marks departure itself. In the hour before a transfer, treatment is usually under way; in the hour before a decision, the patient is still worsening. A model trained on transfers is therefore asked at 1+1 to recognize an earlier state, and the gap closed once the forecasting window exceeded the typical decision-to-transfer interval. Differences in label definition between training and application data are a recognized and easily missed cause of transport failure [34]. Our results suggest a practical rule for ED deployment: models of physiologic events may be transported with monitoring, whereas models of disposition outcomes should be expected to need label harmonization and local adaptation.

### 4.2 Measurement patterns are part of the local process

Temperature’s importance at MIMIC-IV-ED appeared to come less from its value than from whether it was charted. Temperature is usually taken by hand during routine observations, whereas heart rate, blood pressure, and oxygen saturation are followed more closely in acutely ill patients; an absent temperature may mark a patient whose care took priority over routine checks. The association held within triage strata, so it was not simply a proxy for acuity. It was present at both sites where vital signs are charted manually and absent at MC-MED, whose cohort comes from monitored beds and where most windows (60.4%) contained no temperature, so its absence was the norm rather than a signal. Such signals are well described: missingness reflects clinicians’ decisions and operational constraints [22, 33], and a model cannot distinguish process-driven from physiologic patterns [34]. MADE exploited informative missingness to improve ward prediction across hospitals [32]. Our findings add a caution: the same signal is site-specific, informative where the charting routine matched the development site and uninformative where it did not. Event-based representations expose this signal to the model by design, but they also make it auditable, because the presence and timing of each measurement are explicit inputs. For deployment, we suggest monitoring measurement patterns, not only value distributions, as a source of dataset shift.

### 4.3 Representation for sparse ED data

The representation keeps each measurement with its timing and requires no imputation, bin width, or continuous monitoring, which suits a setting in which stays are short and charting is irregular. Because the inputs are limited to vital signs, age, sex, and triage level, they are available in essentially any ED electronic health record; this is what made validation across two countries and two triage instruments feasible without harmonizing laboratory or diagnosis codes. Against a 15-minute grid with forward filling, the event-based representation was modestly better at the development site, similar at Shuang Ho, and worse for two of three outcomes at MC-MED, where values were recorded densely enough that a regular grid may lose little information (Table S8). On wards, MADE found that a no-imputation approach generally outperformed last-observation-carried-forward and multiple imputation [32]; our smaller, site-dependent differences suggest that the benefit depends on charting density. The advantage of the event-based representation therefore lies less in discrimination than in what it avoids: a bin width and an imputation rule that must suit each site’s charting rhythm, and the loss of measurement timing that makes process signals such as the temperature effect visible and auditable.

For ED-to-ICU transfer, the outcome closest to the intended use of MEWS, the models identified 19 to 27 more of every 100 windows preceding transfer at MIMIC-IV-ED and MC-MED at the same specificity as MEWS *≥*4. For tachycardia at MC-MED, MEWS performed comparably; a score that includes heart rate may be a strong baseline for a heart-rate-defined outcome in a continuously monitored population.

### 4.4 Implications for development and deployment

Three practices follow. First, transportability should be reported separately for each outcome, because pooled external performance can hide the difference between outcomes that encode physiology and outcomes that encode local decisions. Second, when a label is derived from a care process, its timestamp should be harmonized, or its offset measured, before a model is transported; at Shuang Ho, a documented decision in place of a departure time was enough to change zero-shot performance at the shortest horizon. Third, because the inputs are standard vital-sign observations, which map to coded resources in common interoperability standards, a model of this kind can be deployed with little site-specific engineering; the corresponding risk is that measurement routines, not only values, differ between sites, and these should be monitored after deployment.

### 4.5 Limitations

Sites differed in more than location: triage instruments, ICU label definitions, and monitoring practice varied together, and we cannot fully separate their effects. A single reading defined the physiologic labels, so a spurious or transient value [56], or tachycardia driven by pain or fever [39], could yield a positive label, although such readings would still warrant review. MEWS was computed without its consciousness component and was not designed to predict specific vital-sign abnormalities, so it is an imperfect comparator for the physiologic outcomes. Because models were trained with class-weighted loss, predicted probabilities overestimate absolute risk; we evaluated discrimination only, and recalibration to each site’s outcome rate would be needed before probabilities are shown to clinicians. A forecasting window could extend beyond ED departure; tachycardia and hypotension after departure could not be observed, and such windows were labeled negative. The Shuang Ho cohort is small and covers four months, which limits precision. Windows were sampled at random positions rather than at every possible time, so results describe discrimination per window rather than alert burden per patient-hour under continuous deployment. We did not compare the models with clinicians’ judgment, and they have not been evaluated prospectively; their effect on decisions, alert burden, and outcomes remains to be established. A silent prospective deployment would test performance and alert burden in real time. Predicted risk could also set how often each patient’s vital signs are measured, as NEWS2 does with its score [48], and wearable sensors could supply denser data than routine charting.

## 5 Conclusions

Event-based models read routinely charted ED vital signs, without imputation or binning, to predict deterioration 1 to 5 hours ahead. Across three health systems in two countries, threshold-defined physiologic outcomes transported without retraining, whereas ICU transfer, a decision-defined outcome, required local adaptation, and part of the learned signal reflected local charting routines. Developers of ED prediction models should assess transportability separately by outcome type and treat measurement patterns as site-specific inputs.

## Ethics statement

The use of Shuang Ho Hospital data was approved by the Institutional Review Board of Taipei Medical University (N202502050), which waived the requirement for informed consent. MIMIC-IV-ED, MIMIC-IV, and MC-MED are deidentified datasets accessed through PhysioNet as credentialed users, after completion of the required CITI Data or Specimens Only Research training and signature of the corresponding data use agreements. Creation of MIMIC-IV and MIMIC-IV-ED was reviewed by the Institutional Review Board of Beth Israel Deaconess Medical Center, and creation of MC-MED by the Stanford University Institutional Review Board; both granted a waiver of informed consent.

## Data and code availability

MIMIC-IV-ED, MIMIC-IV, and MC-MED are available in the PhysioNet repository to credentialed users under the corresponding data use agreements [40, 41, 43]. The Shuang Ho Hospital data are not publicly available because they contain patient-level clinical information, but requests may be considered by the corresponding author subject to institutional approval.

## Author contributions

HCC and TYH contributed equally to this work. HCC developed the methodology and software, performed the formal analysis and investigation, prepared the visualizations, and drafted the manuscript. TYH provided resources, curated and validated the data, and drafted the manuscript. HKC contributed to software development and investigation. JTYL conceived the study, supervised the work, acquired funding, and reviewed and edited the manuscript. All authors read and approved the final manuscript.

## Competing interests

The authors declare no competing interests.

## Data Availability

MIMIC-IV-ED, MIMIC-IV, and MC-MED are available in the PhysioNet repository to credentialed users under the corresponding data use agreements. The Shuang Ho Hospital data are not publicly available because they contain patient-level clinical information, but requests may be considered by the corresponding author subject to institutional approval.

## Acknowledgments

This work was supported by the National Science and Technology Council, Taiwan (NSTC 114-2221-E-002-171-MY3).

## A Additional methods

### Observation and forecasting windows

We fixed the observation window length *t* at 1 hour. Because a stay must last at least as long as the observation window to contribute a sample, a short, fixed *t* keeps more stays eligible; a short *t* also reflects a clinically useful early-warning scenario, in which an alert generated from the most recent data available is most actionable. We evaluated forecasting windows *k* ranging from 1 to 5 hours, denoted “1+k” in the figures and tables. A longer forecasting window is clinically preferable, as stable performance at *k*=3 or *k*=4 hours would allow ED physicians and nurses to be alerted further in advance of clinical deterioration; however, given the constraints of the available data, we also evaluated shorter forecasting windows (*k*=1, *k*=2) to validate model performance across this full range.

### Modified Early Warning Score (MEWS)

To benchmark the models against a widely used bedside early-warning tool, we compared their performance against the Modified Early Warning Score (MEWS) [17]. The standard MEWS is calculated from five physiologic parameters – respiratory rate, heart rate, systolic blood pressure, temperature, and the Alert-Voice-Pain-Unresponsive (AVPU) score of consciousness – with a total score of 5 or more conventionally used to denote high risk [17]. However, AVPU is not routinely recorded in MIMIC-IV-ED [54], MC-MED, or Shuang Ho Hospital. To address this issue, we calculated a modified MEWS that omitted the AVPU component and summed only the remaining four physiologic parameters.

We lowered the high-risk threshold from the conventional MEWS score of 5 or more to a modified MEWS score of 4 or more, reflecting the correspondingly lower maximum attainable score without the AVPU component; the point values assigned to each of the four remaining parameters were unchanged from the original MEWS. For each of the three outcomes, we calculated the worst (highest) modified MEWS observed during the observation window and classified this as a positive prediction if it was 4 or more, and as a negative prediction otherwise; this fixed clinical threshold was applied uniformly across all three outcomes. We additionally used the continuous worst-in-window MEWS score to construct ROC curves and calculate AUROC for each outcome, enabling comparison with the event-based models’ discrimination independent of any single operating point.

We compared the event-based models with the modified MEWS in two ways. First, we calculated the difference in AUROC (event-based models minus modified MEWS). Second, we compared sensitivity at matched specificity: we calculated the specificity of the modified MEWS at its conventional threshold of 4 or more, selected the model threshold yielding the closest specificity at or above this value, and calculated the difference in sensitivity. 95% CIs for both differences were calculated using a paired cluster bootstrap with 1,000 resamples, in which ED stays were resampled and the event-based models and the modified MEWS were evaluated on the same resampled windows. The model threshold was re-derived within each resample. For illustration, we plotted the ROC curves for the 1+3 setting, as in the SHAP analysis; both differences were calculated for all forecasting windows.

### SHAP analysis

We computed SHAP (SHapley Additive exPlanations) [55], a post-hoc model explanation method for interpreting machine learning predictions. It quantifies the contribution of each feature to an individual prediction based on Shapley values from cooperative game theory.

In our research, SHAP values were calculated for each of the nine model inputs: the six vital signs and the three demographic variables. For each vital sign, all of its measurements within the observation window were included or left out together, so each window received one SHAP value per vital sign rather than one per measurement, and an absent demographic input was set to its training-set mean; the value of the vital sign shown in the plots is its mean over the observation window. For illustration, we applied SHAP to the 1+3 setting, explaining up to 200 windows per dataset and outcome (balanced across positive and negative cases) with each window’s out-of-fold model for MIMIC-IV-ED and the 5-fold ensemble for MC-MED and Shuang Ho Hospital.

### Hyperparameter selection

Training a separate model for every outcome, forecasting window, and fold made a full search for each model impractical. For each experiment type, we ran Optuna on the training and validation sets of a subset of settings, selected one well-performing configuration, and used it for all models of that type. The configuration used for the main experiment was: LSTM hidden size 128 with mean pooling over the six vital-sign states; a 2-layer fully connected head with dropout 0.1; binary cross-entropy weighted by the training-set class ratio; Adam with learning rate 2 *×* 10*^−^*^4^, weight decay 10*^−^*^5^, and gradient clipping at 1.0; batch size 64; 20 epochs, keeping the checkpoint with the best validation AUPRC. Fine-tuning used 20 epochs with learning rate 10*^−^*^4^ and cosine decay.

### External-site fine-tuning and native training

To evaluate whether any reduction in performance on the external test sets could be attributed to differences in the underlying data at each site rather than to a limitation in the MIMIC-IV-ED-trained models’ ability to generalize to new deployment settings, we performed two additional analyses. In both, the five fold-specific models were evaluated separately rather than as an ensemble, and performance was summarized as the mean and standard deviation across the five models. First, we fine-tuned the MIMIC-IV-ED-trained models on a subset of each external site’s own data: for each external site (MC-MED, Shuang Ho Hospital), we reserved a fixed 70% of stays as the evaluation set for this analysis, and from the remaining 30% of stays we drew a subset representing 20% of the site’s total stays to fully fine-tune all parameters of the MIMIC-IV-ED-trained models. Each model was evaluated on the fixed 70% evaluation set both before (external test) and after fine-tuning. Second, we trained models natively on each external site’s own data, using the same 5-fold cross-validation procedure applied to MIMIC-IV-ED, with each model evaluated on its own held-out test fold.

### Representation ablation

For the comparison representation, each observation window was divided into four 15-minute cells per vital sign. A cell containing one or more measurements took the last value recorded in the cell; an empty cell took the most recent earlier value (forward filling), and cells before the first measurement of a vital sign, which have no earlier value to carry forward, were masked and excluded from the model input rather than imputed; zero and mean imputation of these cells performed worse in preliminary experiments. The same LSTM backbone and training procedure, including class-weighted loss and the same hyperparameter-selection procedure, were used as for the event-based models. Results are reported as mean *±* SD across the five fold-specific models in the 1+3 setting.

## B Additional tables

**Table S1:** Stay-level outcome prevalence by triage level.

|  | MIMIC-IV-ED | MC-MED | Shuang Ho |
|---|---|---|---|
| ED-to-ICU transfer |  |  |  |
| Level 1 (Resuscitation) | 7,133 (30.9) | 578 (54.6) | 252 (49.8) |
| Level 2 (Emergent) | 9,846 (7.5) | 1,668 (6.0) | 172 (12.5) |
| Level 3 (Urgent) | 1,714 (0.8) | 453 (0.6) | 64 (1.5) |
| Level 4 (Semi-urgent) | 7 (0.0) | 11 (0.1) | 1 (2.1) |
| Level 5 (Non-urgent) | 0 (0.0) | 0 (0.0) | N/A |
| Tachycardia |  |  |  |
| Level 1 (Resuscitation) | 4,614 (20.0) | 283 (26.7) | 80 (15.8) |
| Level 2 (Emergent) | 2,927 (2.2) | 3,056 (11.0) | 93 (6.7) |
| Level 3 (Urgent) | 1,031 (0.5) | 1,923 (2.5) | 44 (1.0) |
| Level 4 (Semi-urgent) | 19 (0.1) | 48 (0.4) | 0 (0.0) |
| Level 5 (Non-urgent) | 0 (0.0) | 2 (0.3) | N/A |
| Hypotension |  |  |  |
| Level 1 (Resuscitation) | 4,011 (17.4) | 387 (36.5) | 180 (35.6) |
| Level 2 (Emergent) | 4,567 (3.5) | 2,884 (10.4) | 136 (9.9) |
| Level 3 (Urgent) | 2,017 (1.0) | 2,943 (3.8) | 143 (3.3) |
| Level 4 (Semi-urgent) | 40 (0.1) | 116 (1.1) | 0 (0.0) |
| Level 5 (Non-urgent) | 1 (0.1) | 6 (0.9) | N/A |

Values are n (%), where % is the proportion of stays at that triage level with the outcome at any time during the ED stay. N/A, no patients at that level.

**Table S2:** Characteristics of the sampled observation windows (1+3 setting).

|  | MIMIC-IV-ED | MC-MED | Shuang Ho |
|---|---|---|---|
| Observation windows, n | 842,849 | 281,494 | 9,365 |
| Stays contributing ≥1 window, n | 365,707 | 105,812 | 6,024 |
| Vital-sign measurements per window, median [IQR] | 6 [6–6] | 58 [12–129] | 6 [5–6] |
| Windows with ≥1 measurement, % |  |  |  |
| Heart rate | 99.2 | 91.1 | 97.1 |
| Respiratory rate | 98.6 | 83.8 | 97.1 |
| Systolic blood pressure | 98.6 | 88.6 | 95.8 |
| Diastolic blood pressure | 98.6 | 88.5 | 95.7 |
| Oxygen saturation | 96.1 | 98.6 | 91.3 |
| Temperature | 82.0 | 39.6 | 63.0 |
| Positive windows, % |  |  |  |
| ED-to-ICU transfer | 3.70 | 1.76 | 3.13 |
| Tachycardia | 0.63 | 2.07 | 1.38 |
| Hypotension | 1.20 | 3.09 | 2.81 |

Values are n, median [IQR], or % of windows. All rows are summarized per observation window, unlike Table 1, which is summarized per ED stay. Up to five nonoverlapping observation windows were sampled per stay.

**Table S3:** Event-based models versus the modified MEWS for ED-to-ICU transfer, by forecasting window.

|  | AUROC |  |  | At modified MEWS ≥4 |  |  |  |
|  |  |  |  |  | Sensitivity |  |  |
| 1+k | Model | MEWS | Δ (95% CI) | Specificity, % | MEWS, % | Model, % | Δ (95% CI), pp |
|---|---|---|---|---|---|---|---|
| **MIMIC-IV-ED** |  |  |  |  |  |  |  |
| 1+1 | 0.913 | 0.667 | 0.246 (0.241 to 0.251) | 96.0 | 17.3 | 44.2 | 27.0 (25.9 to 28.0) |
| 1+2 | 0.915 | 0.690 | 0.225 (0.221 to 0.229) | 96.3 | 20.3 | 46.2 | 25.9 (25.2 to 26.7) |
| 1+3 | 0.909 | 0.704 | 0.205 (0.201 to 0.209) | 96.6 | 22.1 | 45.5 | 23.4 (22.7 to 24.2) |
| 1+4 | 0.906 | 0.712 | 0.194 (0.191 to 0.198) | 96.8 | 23.1 | 44.8 | 21.7 (21.0 to 22.4) |
| 1+5 | 0.902 | 0.715 | 0.187 (0.184 to 0.190) | 96.9 | 23.4 | 43.9 | 20.5 (19.8 to 21.1) |
| **MC-MED** |  |  |  |  |  |  |  |
| 1+1 | 0.869 | 0.733 | 0.135 (0.124 to 0.146) | 88.6 | 39.2 | 60.6 | 21.4 (18.7 to 24.2) |
| 1+2 | 0.865 | 0.743 | 0.122 (0.113 to 0.131) | 88.8 | 41.0 | 61.7 | 20.6 (18.6 to 22.9) |
| 1+3 | 0.857 | 0.748 | 0.109 (0.101 to 0.118) | 88.9 | 41.7 | 62.4 | 20.7 (19.0 to 22.6) |
| 1+4 | 0.855 | 0.749 | 0.106 (0.098 to 0.114) | 89.0 | 41.8 | 62.1 | 20.3 (18.6 to 22.2) |
| 1+5 | 0.849 | 0.751 | 0.098 (0.090 to 0.106) | 89.1 | 41.9 | 61.0 | 19.1 (17.5 to 20.9) |
| **Shuang Ho** |  |  |  |  |  |  |  |
| 1+1 | 0.789 | 0.693 | 0.096 (0.052 to 0.142) | 93.3 | 28.2 | 22.4 | −5.9 (−14.0 to 3.8) |
| 1+2 | 0.840 | 0.707 | 0.133 (0.101 to 0.168) | 93.5 | 28.0 | 34.8 | 6.9 (−1.2 to 14.6) |
| 1+3 | 0.851 | 0.717 | 0.134 (0.103 to 0.167) | 93.6 | 29.3 | 41.5 | 12.2 (4.2 to 19.2) |
| 1+4 | 0.853 | 0.717 | 0.136 (0.107 to 0.168) | 93.6 | 28.7 | 41.7 | 13.0 (6.6 to 20.4) |
| 1+5 | 0.855 | 0.713 | 0.142 (0.114 to 0.173) | 93.7 | 28.2 | 41.2 | 13.0 (6.0 to 20.2) |

1+*k* denotes the observation + forecasting window. Sensitivity of the event-based models is reported at the specificity of the modified MEWS at its conventional threshold of 4 or more. Δ denotes model minus modified MEWS; pp, percentage points; Δ was calculated before rounding. 95% CIs for Δ were calculated using a paired cluster bootstrap with 1,000 resamples of ED stays.

**Table S4:** Event-based models versus the modified MEWS for tachycardia, by forecasting window.

|  | AUROC |  |  | At modified MEWS ≥4 |  |  |  |
|  |  |  |  |  | Sensitivity |  |  |
| 1+k | Model | MEWS | Δ (95% CI) | Specificity, % | MEWS, % | Model, % | Δ (95% CI), pp |
|---|---|---|---|---|---|---|---|
| **MIMIC-IV-ED** |  |  |  |  |  |  |  |
| 1+1 | 0.958 | 0.925 | 0.032 (0.028 to 0.036) | 96.2 | 76.3 | 82.9 | 6.6 (5.0 to 7.8) |
| 1+2 | 0.949 | 0.908 | 0.041 (0.037 to 0.045) | 96.2 | 70.1 | 78.0 | 7.9 (6.9 to 9.1) |
| 1+3 | 0.942 | 0.896 | 0.047 (0.043 to 0.051) | 96.3 | 66.2 | 75.1 | 8.8 (7.8 to 9.9) |
| 1+4 | 0.936 | 0.886 | 0.050 (0.046 to 0.054) | 96.3 | 63.6 | 72.5 | 8.9 (7.9 to 10.1) |
| 1+5 | 0.930 | 0.880 | 0.050 (0.046 to 0.054) | 96.3 | 61.7 | 70.1 | 8.5 (7.4 to 9.6) |
| **MC-MED** |  |  |  |  |  |  |  |
| 1+1 | 0.908 | 0.911 | −0.004 (−0.009 to 0.001) | 89.4 | 81.8 | 76.8 | −5.1 (−6.5 to −3.7) |
| 1+2 | 0.885 | 0.893 | −0.008 (−0.013 to −0.002) | 89.6 | 77.0 | 71.0 | −6.0 (−7.4 to −4.8) |
| 1+3 | 0.877 | 0.882 | −0.005 (−0.010 to 0.001) | 89.7 | 74.2 | 70.1 | −4.1 (−5.3 to −2.9) |
| 1+4 | 0.879 | 0.876 | 0.003 (−0.003 to 0.008) | 89.8 | 72.8 | 71.3 | −1.5 (−2.6 to −0.3) |
| 1+5 | 0.873 | 0.872 | 0.001 (−0.004 to 0.006) | 89.8 | 71.9 | 69.8 | −2.1 (−3.4 to −0.9) |
| **Shuang Ho** |  |  |  |  |  |  |  |
| 1+1 | 0.968 | 0.935 | 0.033 (0.017 to 0.054) | 93.6 | 85.7 | 89.3 | 3.6 (−1.4 to 8.6) |
| 1+2 | 0.938 | 0.905 | 0.033 (0.013 to 0.056) | 93.8 | 78.8 | 80.5 | 1.8 (−3.0 to 8.0) |
| 1+3 | 0.931 | 0.876 | 0.055 (0.027 to 0.094) | 93.9 | 74.6 | 76.1 | 1.5 (−2.8 to 5.8) |
| 1+4 | 0.930 | 0.873 | 0.057 (0.027 to 0.093) | 93.9 | 73.4 | 76.2 | 2.8 (−2.0 to 6.8) |
| 1+5 | 0.931 | 0.871 | 0.060 (0.031 to 0.094) | 94.0 | 72.1 | 74.0 | 1.9 (−1.9 to 6.2) |

1+*k* denotes the observation + forecasting window. Sensitivity of the event-based models is reported at the specificity of the modified MEWS at its conventional threshold of 4 or more. Δ denotes model minus modified MEWS; pp, percentage points; Δ was calculated before rounding. 95% CIs for Δ were calculated using a paired cluster bootstrap with 1,000 resamples of ED stays.

**Table S5:** Event-based models versus the modified MEWS for hypotension, by forecasting window.

|  | AUROC |  |  | At modified MEWS ≥4 |  |  |  |
|  |  |  |  |  | Sensitivity |  |  |
| 1+k | Model | MEWS | Δ (95% CI) | Specificity, % | MEWS, % | Model, % | Δ (95% CI), pp |
|---|---|---|---|---|---|---|---|
| **MIMIC-IV-ED** |  |  |  |  |  |  |  |
| 1+1 | 0.956 | 0.846 | 0.110 (0.105 to 0.115) | 96.1 | 39.5 | 77.0 | 37.5 (36.0 to 38.9) |
| 1+2 | 0.943 | 0.825 | 0.118 (0.113 to 0.122) | 96.2 | 36.0 | 70.0 | 34.1 (32.8 to 35.4) |
| 1+3 | 0.932 | 0.812 | 0.120 (0.115 to 0.124) | 96.2 | 34.2 | 65.8 | 31.6 (30.4 to 32.9) |
| 1+4 | 0.927 | 0.803 | 0.124 (0.120 to 0.128) | 96.3 | 32.9 | 64.0 | 31.1 (29.9 to 32.3) |
| 1+5 | 0.922 | 0.796 | 0.127 (0.122 to 0.131) | 96.3 | 32.0 | 62.1 | 30.1 (28.9 to 31.3) |
| **MC-MED** |  |  |  |  |  |  |  |
| 1+1 | 0.859 | 0.747 | 0.112 (0.104 to 0.119) | 88.9 | 42.4 | 68.8 | 26.3 (24.8 to 27.9) |
| 1+2 | 0.833 | 0.726 | 0.108 (0.101 to 0.114) | 89.1 | 39.1 | 62.8 | 23.8 (22.4 to 25.2) |
| 1+3 | 0.822 | 0.715 | 0.106 (0.100 to 0.113) | 89.2 | 37.0 | 60.2 | 23.3 (21.9 to 24.6) |
| 1+4 | 0.814 | 0.710 | 0.104 (0.097 to 0.110) | 89.2 | 36.2 | 58.6 | 22.4 (21.1 to 23.7) |
| 1+5 | 0.811 | 0.707 | 0.104 (0.097 to 0.110) | 89.3 | 35.7 | 58.0 | 22.3 (21.0 to 23.6) |
| **Shuang Ho** |  |  |  |  |  |  |  |
| 1+1 | 0.959 | 0.863 | 0.096 (0.072 to 0.121) | 93.5 | 42.9 | 84.7 | 41.7 (33.1 to 50.0) |
| 1+2 | 0.940 | 0.834 | 0.106 (0.085 to 0.128) | 93.7 | 39.7 | 75.6 | 35.9 (28.5 to 43.5) |
| 1+3 | 0.937 | 0.837 | 0.100 (0.081 to 0.121) | 93.9 | 40.1 | 74.9 | 34.8 (26.8 to 42.1) |
| 1+4 | 0.926 | 0.823 | 0.103 (0.083 to 0.126) | 94.0 | 37.8 | 70.7 | 32.9 (25.6 to 40.4) |
| 1+5 | 0.918 | 0.806 | 0.111 (0.092 to 0.133) | 94.0 | 35.8 | 67.8 | 31.9 (25.1 to 39.1) |

1+*k* denotes the observation + forecasting window. Sensitivity of the event-based models is reported at the specificity of the modified MEWS at its conventional threshold of 4 or more. Δ denotes model minus modified MEWS; pp, percentage points; Δ was calculated before rounding. 95% CIs for Δ were calculated using a paired cluster bootstrap with 1,000 resamples of ED stays.

**Table S6:** AUPRC for ED-to-ICU transfer at external sites: zero-shot, fine-tuned, and native models. Values are mean *±* SD across the five fold-specific models. External test, MIMIC-IV-ED models without retraining; 20% fine-tuning, after full fine-tuning on 20% of the site’s stays; 5-fold, native training on site data. Change columns show the difference from the external test.

| **MC-MED** |  |  |  |  |  |
| 1+k | External test | 20% fine-tuning | Change | 5-fold | Change |
|---|---|---|---|---|---|
| 1+1 | 0.0625 ± 0.0085 | 0.1753 ± 0.0045 | +0.1128 | 0.1931 ± 0.0147 | +0.1306 |
| 1+2 | 0.1399 ± 0.0244 | 0.2657 ± 0.0048 | +0.1258 | 0.2833 ± 0.0245 | +0.1434 |
| 1+3 | 0.1571 ± 0.0088 | 0.2937 ± 0.0045 | +0.1366 | 0.3154 ± 0.0198 | +0.1583 |
| 1+4 | 0.1862 ± 0.0102 | 0.3068 ± 0.0077 | +0.1206 | 0.3296 ± 0.0217 | +0.1434 |
| 1+5 | 0.1978 ± 0.0078 | 0.3127 ± 0.0053 | +0.1149 | 0.3373 ± 0.0176 | +0.1395 |
| **Shuang Ho** |  |  |  |  |  |
| 1+k | External test | 20% fine-tuning | Change | 5-fold | Change |
| 1+1 | 0.0605 ± 0.0039 | 0.0815 ± 0.0016 | +0.0210 | 0.1005 ± 0.0273 | +0.0400 |
| 1+2 | 0.1060 ± 0.0090 | 0.1222 ± 0.0078 | +0.0162 | 0.1370 ± 0.0302 | +0.0310 |
| 1+3 | 0.1436 ± 0.0098 | 0.1492 ± 0.0082 | +0.0056 | 0.1540 ± 0.0263 | +0.0104 |
| 1+4 | 0.1601 ± 0.0128 | 0.1644 ± 0.0083 | +0.0043 | 0.1589 ± 0.0275 | −0.0012 |
| 1+5 | 0.1610 ± 0.0136 | 0.1655 ± 0.0044 | +0.0045 | 0.1765 ± 0.0476 | +0.0155 |

**Table S7:** Window-level positive rate by whether temperature was measured, stratified by triage level (1+3).

|  |  |  |  | ED-to-ICU transfer |  |  | Hypotension |  |  | Tachycardia |  |  |
| Site | Triage | Windows, n | Temp., % | Meas. | Not | Ratio | Meas. | Not | Ratio | Meas. | Not | Ratio |
|---|---|---|---|---|---|---|---|---|---|---|---|---|
| MIMIC-IV-ED | All | 842,849 | 82.0 | 2.59 | 8.76 | 3.4 | 0.94 | 2.41 | 2.6 | 0.48 | 1.30 | 2.7 |
|  | Levels 1–2 | 372,192 | 73.3 | 6.02 | 12.36 | 2.1 | 1.90 | 3.16 | 1.7 | 1.02 | 1.72 | 1.7 |
|  | Levels 3–5 | 470,657 | 88.8 | 0.36 | 1.97 | 5.5 | 0.31 | 0.99 | 3.2 | 0.14 | 0.51 | 3.8 |
| MC-MED | All | 281,494 | 39.6 | 1.73 | 1.78 | 1.0 | 3.56 | 2.79 | 0.8 | 2.45 | 1.81 | 0.7 |
|  | Levels 1–2 | 75,387 | 38.6 | 5.70 | 5.10 | 0.9 | 7.26 | 4.94 | 0.7 | 5.69 | 3.82 | 0.7 |
|  | Levels 3–5 | 206,107 | 40.0 | 0.32 | 0.53 | 1.7 | 2.26 | 1.98 | 0.9 | 1.31 | 1.06 | 0.8 |
| Shuang Ho | All | 9,365 | 63.0 | 1.61 | 5.71 | 3.5 | 1.42 | 5.16 | 3.6 | 0.75 | 2.45 | 3.3 |
|  | Levels 1–2 | 3,093 | 52.6 | 4.79 | 12.07 | 2.5 | 3.63 | 10.30 | 2.8 | 1.54 | 4.91 | 3.2 |
|  | Levels 3–5 | 6,272 | 68.1 | 0.40 | 1.05 | 2.6 | 0.59 | 1.40 | 2.4 | 0.44 | 0.65 | 1.5 |

Each sampled observation window is counted once. Temp., windows with ≥1 temperature measurement; Meas. and Not, percentage of windows followed by the outcome when temperature was or was not measured in the window; Ratio, Not divided by Meas.

**Table S8:** Event-based representation versus a 15-minute grid with forward filling (1+3 setting).

|  |  | AUROC |  | AUPRC |  |
| Outcome | Site | Event-based | 15-min grid | Event-based | 15-min grid |
|---|---|---|---|---|---|
| ED-to-ICU transfer | MIMIC-IV-ED | 0.909 ± 0.003 | 0.896 ± 0.003 | 0.331 ± 0.011 | 0.296 ± 0.009 |
|  | MC-MED | 0.842 ± 0.007 | 0.863 ± 0.003 | 0.158 ± 0.008 | 0.177 ± 0.004 |
|  | Shuang Ho | 0.849 ± 0.001 | 0.847 ± 0.002 | 0.141 ± 0.004 | 0.133 ± 0.001 |
| Tachycardia | MIMIC-IV-ED | 0.943 ± 0.006 | 0.940 ± 0.005 | 0.350 ± 0.014 | 0.340 ± 0.015 |
|  | MC-MED | 0.872 ± 0.006 | 0.891 ± 0.003 | 0.431 ± 0.017 | 0.435 ± 0.005 |
|  | Shuang Ho | 0.930 ± 0.002 | 0.927 ± 0.003 | 0.394 ± 0.010 | 0.367 ± 0.011 |
| Hypotension | MIMIC-IV-ED | 0.933 ± 0.004 | 0.930 ± 0.003 | 0.326 ± 0.012 | 0.303 ± 0.008 |
|  | MC-MED | 0.817 ± 0.003 | 0.812 ± 0.004 | 0.305 ± 0.004 | 0.284 ± 0.007 |
|  | Shuang Ho | 0.936 ± 0.001 | 0.937 ± 0.001 | 0.415 ± 0.010 | 0.416 ± 0.006 |

Values are mean ± SD across the five fold-specific models, each evaluated separately: on its own held-out test fold at MIMIC-IV-ED and on the full cohort at each external site. Values therefore differ slightly from the pooled and ensemble estimates in the main text.

## C Additional figures

**Figure S1:**
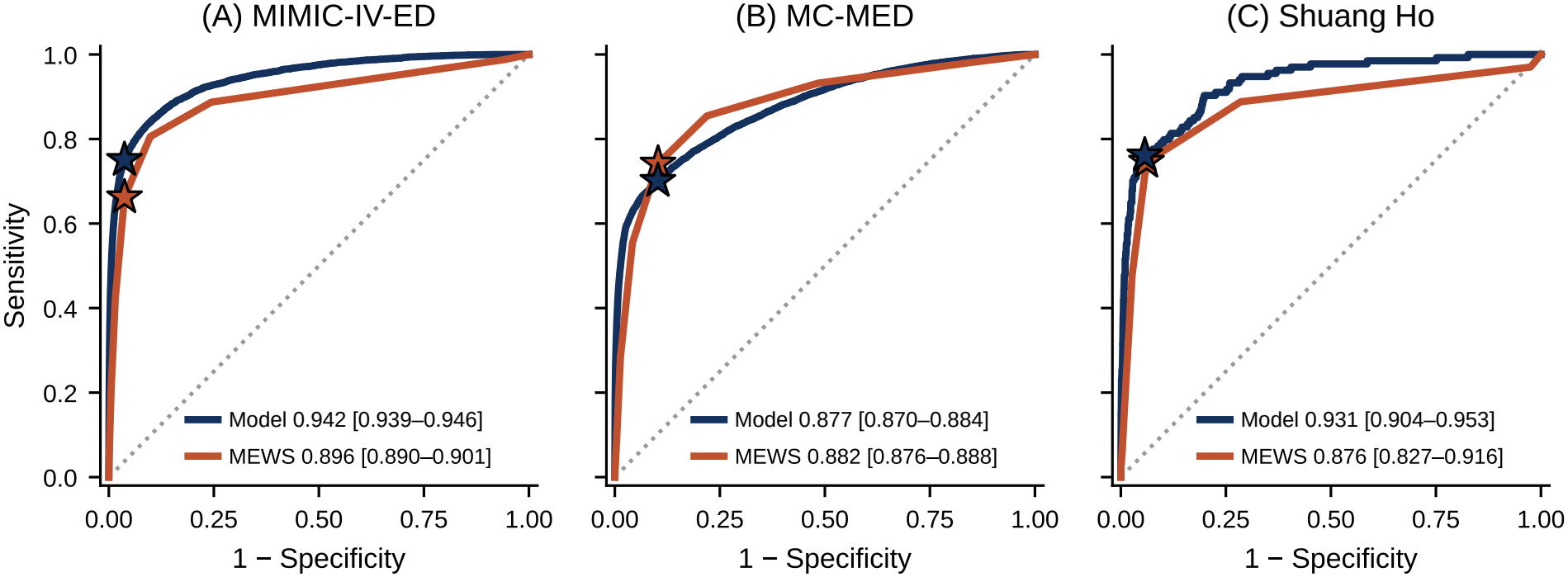
ROC curves of the models and the modified MEWS for tachycardia (1+3). Panels show (A) MIMIC-IV-ED, (B) MC-MED, and (C) Shuang Ho. The MEWS curve connects integer thresholds. Orange star, MEWS *≥*4; navy star, model at the same specificity. Legend values are AUROC (95% CI).

**Figure S2:**
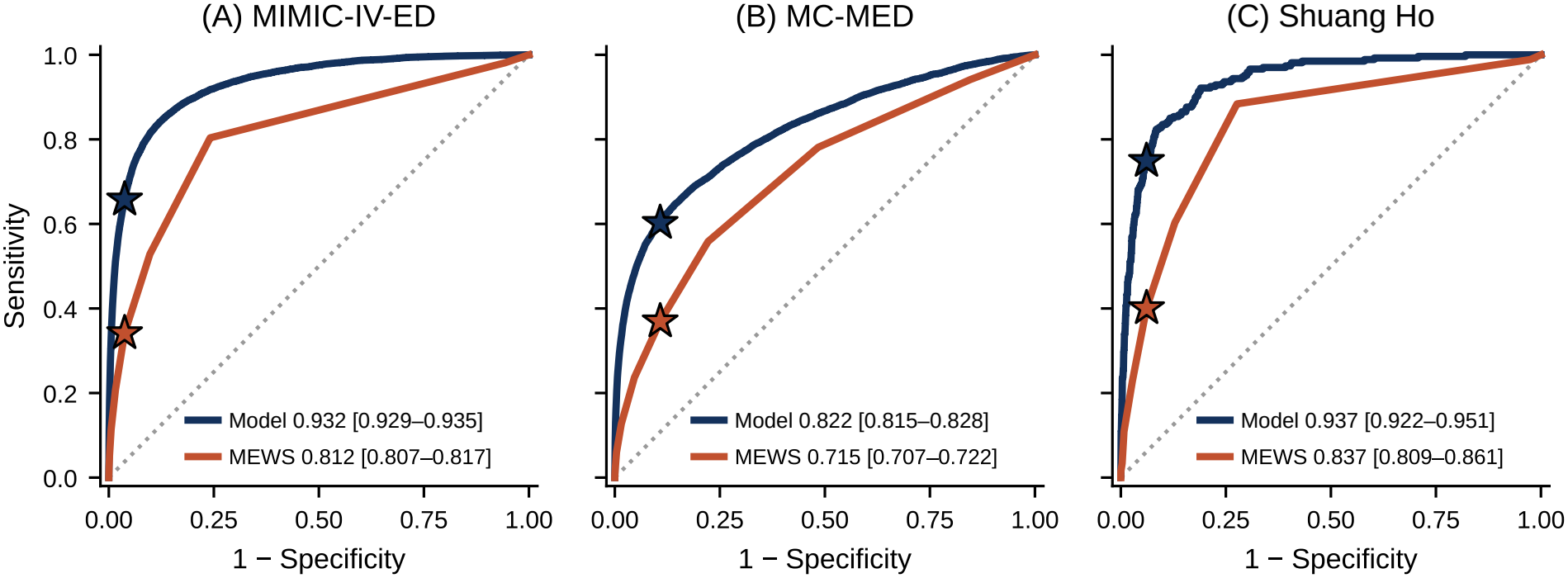
ROC curves of the models and the modified MEWS for hypotension (1+3). Panels show (A) MIMIC-IV-ED, (B) MC-MED, and (C) Shuang Ho. Conventions as in Figure S1.

**Figure S3:**
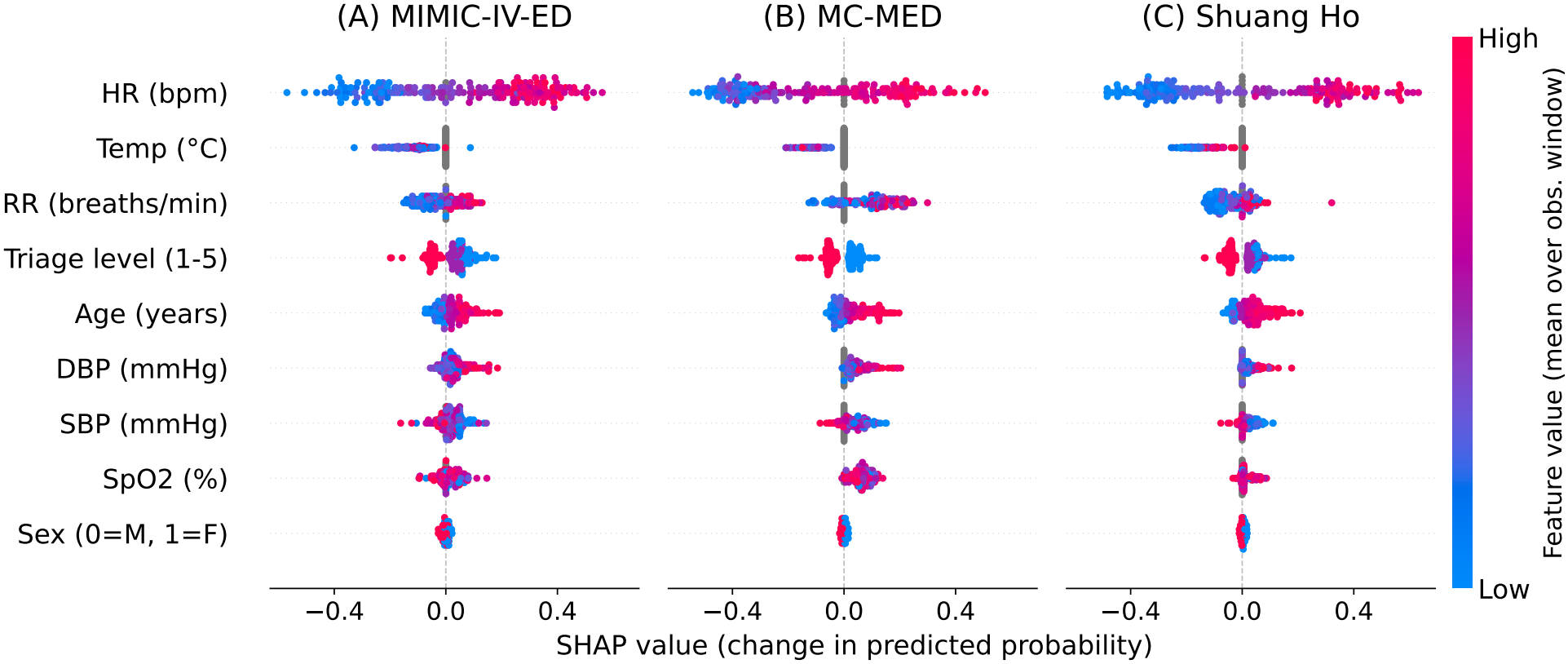
SHAP values for tachycardia (1+3). Panels show (A) MIMIC-IV-ED, (B) MC-MED, and (C) Shuang Ho. Each point is one observation window; position shows the input’s contribution to predicted probability and color its value (window mean). Gray points are windows in which that vital sign was not measured. Inputs are ordered by mean absolute SHAP value at MIMIC-IV-ED, and the same order is used in all panels.

**Figure S4:**
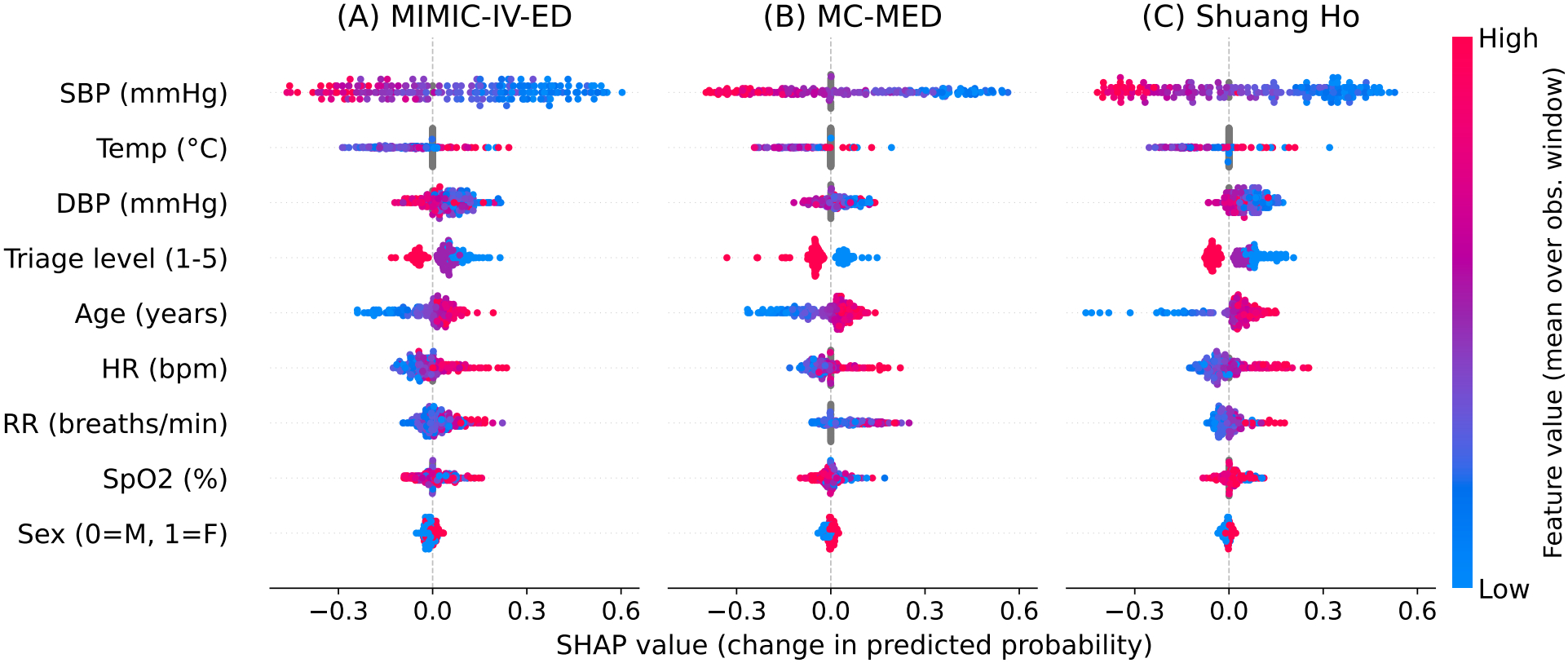
SHAP values for hypotension (1+3). Panels show (A) MIMIC-IV-ED, (B) MC-MED, and (C) Shuang Ho. Conventions as in Figure S3.

## Notes

### Competing Interest Statement

The authors have declared no competing interest.

### Author Declarations

This study was conducted in accordance with the Declaration of Helsinki. The use of Shuang Ho Hospital data was approved by the Institutional Review Board of Taipei Medical University (N202502050), which waived the requirement for informed consent.

